# Formation of a U.S. state-wide observational pregnancy cohort using remote methodologies

**DOI:** 10.64898/2026.12.23.26371375

**Authors:** Emily S. Barrett, Melissa Weidner, Hanjun Chen, Alicia Legard, Natale Mazzaferro, Patricia Greenberg, Sadaf Areej, Dipa Dev, Harini P. Maddumage, Cristal Velez-Rosa, Veenat Parmar, Ashleie E. Gordy, Michelle Jansen, Alyssa Juenke, Meliza Talaue-Weeast, Zhan Gao, Liisa Veerus, Reynold A. Panettieri, Gloria Bachmann, Daniel B. Horton, Maria Gloria Dominguez-Bello, Martin J. Blaser

## Abstract

**Background:** Spurred by technological advances, remote research offers numerous benefits including the ability to quickly reach more participants, cost savings, and participant convenience. Yet there are currently few fully remote pregnancy cohorts and important questions remain around how to most effectively reach diverse populations and collect remote biospecimens feasibly.

**Objective:** Within the context of a new, state-wide remote pregnancy cohort focused on the early life microbiome, we compared different recruitment modalities in terms of: (1) success in recruitment and remote data/biospecimen collection from pregnant participants; and (2) participant demographics.

**Methods:** The New Jersey Kids Study (NJKS) remotely recruited pregnant participants from 2025-2026 through social media, electronic health records [EHR], and community-based organizations [CBOs]. Participants who completed an online baseline questionnaire (including items on sociodemographics, pregnancy, health, and lifestyle) were sent a kit with materials for collection of urine, blood, and stool as well as oral, nasal, skin and vaginal swabs. We compared recruitment modalities in terms of recruitment, enrollment, and participant characteristics. We evaluated the association between recruitment modality and full completion of the baseline visit (defined as questionnaire completion and return of the baseline biospecimen kit) using adjusted logistic regression.

**Results:** Over a 12-month period, 1571 eligible women completed an online screener and 843 (53.7%) consented to participate. On average, 42, 24, and 5 new participants per month were consented through social media, EHRs, and CBOs, respectively. Ultimately, 691 women provided baseline questionnaire data, approximating the diversity of NJ (45.9% non-Hispanic White, 23.7% Hispanic, 13.3% non-Hispanic Black, 9.0% non-Hispanic Asian, and 3.6% multiracial) and representing all 21 NJ counties. Participant demographics (e.g., age, race/ethnicity, partnership status, income, primary language, natality, and education) significantly differed by recruitment modality (all p<0.01), with participants recruited through social media tending to be more affluent and those recruited through EHR, more marginalized. Of those consented, 41.5% completed all baseline activities with similar rates for the three recruitment sources. Biospecimen collection rates were high (urine and swabs: >98%; stool: 77.8%; blood: 67.6%). Compared to participants recruited through social media, full completion of the baseline visit did not significantly differ among the CBO-recruited (OR: 1.23; 95%CI: 0.66, 2.32) and EHR-recruited (OR: 1.32, 95%CI: 0.89, 1.95) participants.

**Conclusions:** Establishing a fully remote cohort with extensive biospecimen self-collection was feasible. Both social media and EHRs were effective recruitment modalities. Social media offered the most rapid recruitment and greatest geographic reach, whereas EHRs offered lower cost and greater participant diversity. Attrition was greater than expected for clinic-based studies, but did not differ by recruitment source. Strategies to optimize retention will be particularly important in this and similar remote cohorts.

## Introduction

For decades, pregnancy cohort studies have provided critical insights into how prenatal and early life exposures can shape the course of pregnancy and impact children’s health (1, 2). Traditionally, pregnancy cohort studies have relied upon in-person recruitment at prenatal clinics, primarily at academic medical centers. Advantages of that approach include leveraging routine clinical visits to enhance recruitment and retention, convenient in-person biospecimen collection by experienced study personnel, engagement through trusted clinical providers, and direct linkage to electronic health records (EHR). At the same time, the traditional in-person approach has important limitations. Having research personnel stationed in obstetric clinics can be extremely costly and as such, most in-person pregnancy cohorts are by necessity limited to a geographically-constrained patient population served by a single medical center. This may result in a relatively homogeneous sample or one that is not representative of the broader geographical area of interest. Moreover, the recruitment rate depends on the size of the patient population served by that center, which may delay accrual and impede scientific progress. Access to private space needed for study activities and coordination with clinical care teams present additional logistical challenges in busy patient-care settings. Additionally, with the advent of remote engagement modalities (e.g., Zoom), study participants often express preferences to minimize in-person activities in favor of more convenient options (e.g., at home web-based “visits” or web-based questionnaires) (3, 4).

In 2022, our team was awarded funding through the state of New Jersey to study the role of the early life microbiome in health and disease. We met with key stakeholders including representatives from major birth hospitals from the leading health systems around the state. We established working groups comprised of over 100 experts spanning multiple relevant disciplines (e.g., obstetrics, pediatrics, neurodevelopment, obesity, and allergy) to guide protocol development (5). Then we held a series of focus groups and individual interviews with pregnant women and new mothers from around the state to understand their motivators and barriers to participation in pregnancy cohort studies (3, 4). The culmination of this 2-year planning process was the decision to develop the New Jersey Kids Study (NJKS) as a fully remote pregnancy cohort, meaning that there would be no scheduled face-to-face engagement with participants either in person or over video-conferencing applications like Zoom. Instead, participants would complete remote “visits” including surveys and biospecimen collection at home without real-time assistance from research staff. To date, several fully remote cohorts have been successfully established based in special populations, such as people living with HIV (6) or multiple sclerosis (7). However there have been very few examples of fully remote observational cohorts focused on pregnant or reproductive age women to inform best practices in remote recruitment and retention (for notable exceptions, see (8) and (9)). In light of that gap and our desire to reach a broad sample of pregnant women across the state, our NJKS protocols leveraged three distinct recruitment modalities: our health system’s EHR; social media; and community-based organizations (CBOs). The aims of this analysis were to compare these three recruitment modalities in terms of: (1) success in recruitment, enrollment, and participant engagement (including completion of baseline survey data and biospecimen collection), and (2) participant demographics.

## Methods

### Study Design and Population

In May 2025, following a pilot study, the NJKS was launched as a fully remote pregnancy cohort with multi-modal recruitment. Initial inclusion criteria were age ≥18 years, ≤35 weeks gestation, residing in NJ, able to communicate in English or Spanish, willing to provide access to medical records, and planning to keep the child. Upon digital consent, participants were provided with a link to an online questionnaire; after questionnaire completion, participants provided their address for shipment of a biospecimen kit. For this analysis, completion of all baseline study activities was defined as submitting the initial online questionnaire and returning the initial biospecimen kit.

The number of prenatal “visits” (including the baseline visit described above) varied depending on the trimester of enrollment, such that participants who enrolled in the first, second, and third trimesters completed up to 3, 2, and 1 prenatal visits, respectively. Follow-up visits mirrored the baseline visit whereby an electronic survey was shared and upon completion of that survey, a remote biospecimen collection kit was sent to the participant’s home. Postnatal visits at 1-6 and 12 months after delivery were similar, with the addition of remotely collected biospecimens from babies as well as mothers. Although the study was designed such that participants could complete data and sample collection independently, staff support was available and participants were encouraged to reach out by phone, text, or e-mail as needed using contact information provided on all materials. Similarly, throughout the study as needed, staff followed up with participants by phone, text, or e-mail regarding missing or incomplete study questionnaires or biospecimen kits. All participant facing materials and communications were available in English and Spanish. Follow-up of NJKS participants is ongoing and thus here, we focus specifically on the baseline visit with future work planned to assess retention at later timepoints. The current analysis includes participants recruited and data collected from May 1, 2025 through April 30, 2026. The study was approved by the Institutional Review Board at Rutgers University and all participants signed digital informed consent prior to participation.

### Recruitment modalities

Below we describe the three recruitment modalities for the NJKS in greater detail. For a small number of consented participants (n=26) the mode of recruitment either could not be definitively determined or did not clearly fit into one of the main three recruitment modalities (e.g., word of mouth); given the focus of the current paper, those participants are not included in analyses.

#### Electronic Health Records (EHRs)

The Robert Wood Johnson-Barnabas Health (RWJBH) System uses a unified Epic EHR system which allows for standardized study recruitment messages to be sent in bulk to potentially eligible participants within the 11-hospital health system. Each week, women with a new diagnosis of pregnancy in the RWJBH system received a message in their Epic patient portal (MyChart) consisting of a NJKS study flyer and a short summary of the study. Contact information for the study team, including email and telephone number, was embedded within the message along with a web link and a QR code to allow interested women to directly access the NJKS website (www.njks.rutgers.edu). The website included more detailed study information and an online eligibility screener. Those who screened as eligible were invited to proceed to online consent. In addition to directly accessing the study website, within the patient portal, patients could click to indicate interest or decline participation. For those who expressed interest but did not directly enroll through the patient portal, research coordinators attempted to contact the potential participants, reiterating key study components and providing a direct link to the study platform.

#### Community Based Organizations (CBOs)

Based on prior relationships and their broad geographic reach with local families as well as collaborating maternal-child health organizations across the state, we engaged three leading NJ CBOs to support study outreach and recruitment: Partnership for Maternal and Child Health of Northern New Jersey, Central Jersey Family Health Consortium, and The Cooperative (representing Southern NJ). CBOs were provided physical recruitment materials (e.g., flyers, postcards) to share with interested families and partner organizations, including at community events. In addition, CBOs were provided a digital “Social Media Tool Kit” with pre-made social media posts, links, and QR codes to post on their social media accounts. Links provided in the tool kit directed participants to the NJKS website and screening platform. CBOs were encouraged to “tag” the NJKS social media accounts in their posts and provide accessible links to the NJKS website. CBOs were provided with a stipend to support staff effort allocated to publicizing the study.

#### Social media

Our social media strategy was developed and executed by Build Clinical, a data-driven platform designed to help academic researchers enroll participants by leveraging social media, software, and machine learning. Using algorithms to target potentially pregnant women in New Jersey, Build Clinical generated customized NJKS content on search engines, health websites, and social media platforms. Individuals who clicked on the Build Clinical content were directed to a study-specific landing page including a pre-screener assessing key eligibility criteria. Submitted responses were then routed securely to Build Clinical’s platform, where all participant information was encrypted and maintained in accordance with HIPAA compliance requirements. Potential participants completed a pre-screener that included eligibility questions to determine whether they qualified for the study. Build Clinical then regularly provided the team with a list of all individuals who completed the screening process.

### Study Enrollment

Given that no direct interaction with study staff was required for remote recruitment and consent, the NJKS website included informational videos and simple instructions to guide potential participants through the enrollment process. After determining eligibility (but prior to providing informed consent), prospective participants were asked to view three brief orientation videos. The first video provided a high-level overview of the study and its goals. The second video was part of the consent process, offering a more detailed description of study protocols and what to expect as a participant. The third video familiarized participants with the process of remote biospecimen collection, including reviewing the contents of the biospecimen kit, instructions for sample collection, and procedures for returning samples. All videos were presented in English with Spanish subtitles.

### Study Visits

At each timepoint, the study visit started with a REDCap questionnaire (generally 20-30 minutes in length) with content differing by visit timepoint and including sociodemographic characteristics, medical and pregnancy history, mental and physical health, lifestyle, birth, and infant health. Participants received automated email and text reminders at designated intervals to ensure study materials were completed in a timely manner. To support participant engagement, participants had the option to connect with a team member through live zoom or phone assistance during weekday business hours.

Upon completion of each questionnaire and address confirmation, biospecimen collection kits were shipped via UPS. Prenatal biospecimen kits included materials for urine and stool collection as well as swabs for collections from the skin (forearm and forehead), oral cavity, nasal cavity, and vagina. Participants were also invited to request, if interested, a capillary blood collection using the TAP-Micro® or TAP® Micro Select device (YourBio Health). These home-based, bladeless microneedle devices collect whole capillary blood with minimal discomfort. Along with the collection materials, all biospecimen kits included an instruction booklet with QR codes linked to video demonstrations of the various sample collections. To promote study engagement and optimize biospecimen collection, each kit also contained a contact card featuring names, photographs, and contact details for the study staff in case participants needed support. At each timepoint, participants self-collected all specimens, recording collection date and time and other information on the Sample Collection Forms, and study staff arranged at-home pickup of the completed specimen kit through Uber Health or a courier service. Completed kits were delivered to the Rutgers Center for Advanced Biotechnology & Medicine (CABM), where urine samples were tested with standard at-home pregnancy kits (Rapid Response™ hCG Pregnancy Test Strip, BTNX) to confirm pregnancy; all participant pregnancies were successfully confirmed. All samples were then processed and stored at −80°C pending future analysis. Participants received an incentive for their time after completion of each visit, with an additional incentive after the return of each stool and blood specimen, recognizing the more challenging nature of those collections.

### Statistical Analysis

Recruitment, participation, and participant characteristics were summarized overall and by recruitment modality using frequencies and percentages for categorical variables and means and standard deviations or medians and interquartile ranges for continuous variables, as appropriate. Percentages for recruitment and participation outcomes were calculated using stage-specific denominators. Full completion of baseline study activities was defined as documented completion of the baseline questionnaire and return of at least one corresponding baseline biospecimen. Group comparisons were conducted using Fisher’s exact test, Pearson’s chi-square test, Welch’s one-way analysis of variance, or Kruskal–Wallis tests.

Multivariable logistic regression was used to examine factors associated with full completion of baseline study activities among participants with baseline questionnaire data. Covariates included sociodemographic and reproductive characteristics, recruitment modality, and trimester at enrollment. Missing covariate values were addressed using multiple imputation by chained equations (MICE), with 30 imputed datasets and 20 iterations. Predictive mean matching was used for continuous variables, and logistic or multinomial logistic regression for categorical variables, as appropriate. Estimates were pooled using Rubin’s rules and reported as adjusted odds ratios with 95% confidence intervals. Complete-case analyses were conducted as sensitivity analyses. All statistical analyses were conducted using R statistical software.

To provide context regarding the demographic composition of the NJKS cohort, participant characteristics are presented alongside publicly available 2025-2026 New Jersey birth statistics obtained from the New Jersey Department of Health State Health Assessment Data (NJ SHAD) system (10). These comparisons are descriptive, with no formal statistical testing due to differences in population selection, variable definitions, and available summary data.

## Results

### Description of NJKS study flow and participants

From May 1, 2025 through April 30, 2026, 2278 individuals entered the screening process, of which 1955 could be definitively assigned to one of the three recruitment modalities. Of those, 1571 (80.4%) were eligible to participate (**Table 1; Supplemental Figure 1**). The main reasons for ineligibility were not being pregnant (n=151) or unwillingness to grant the study team permission to access medical records related to the pregnancy (n=100) (**Supplemental Table 1**). Of those who screened as eligible, 843 (53.7%) consented to participate (**Table 1; Supplemental Figure 1)**.

**Table 1.**
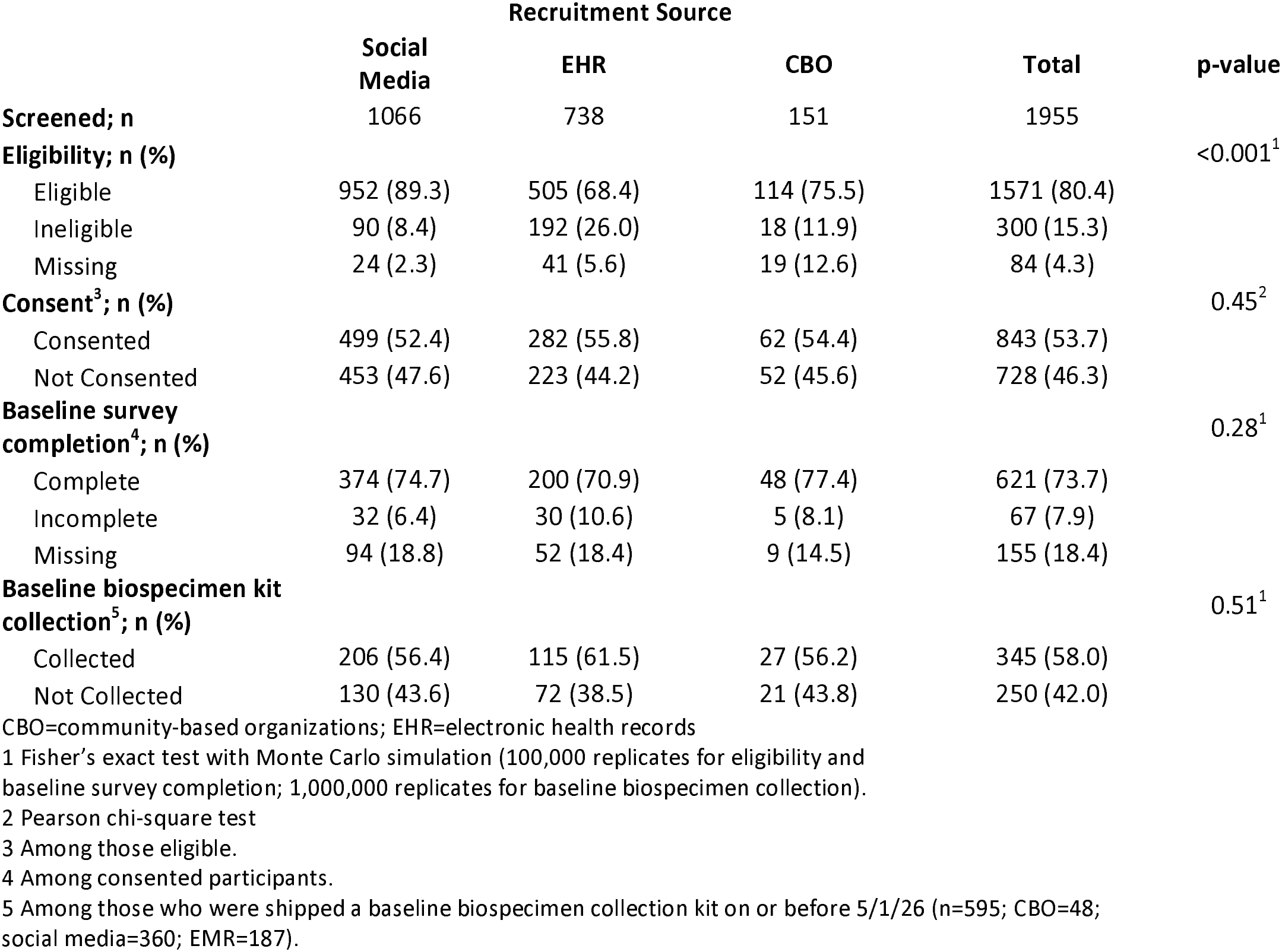
Recruitment and completion of New Jersey Kids Study (NJKS) baseline study activities overall and by recruitment source (May 1, 2025-April 31, 2026).

Among those consented, 621 (73.7%) fully completed the online baseline questionnaire, with an additional 67 (7.9%) partially completing it (**Table 1; Supplemental Figure 1**). Of the participants who provided baseline questionnaire data, most initiated participation in the first (41.1%) or second (41.2%) trimester (**Table 2**). On average, participants were 32.4 years of age at enrollment, with diverse racial and ethnic representation (45.9% non-Hispanic White, 23.7% Hispanic, 13.3% non-Hispanic Black/African-American, 9.0% non-Hispanic Asian, and 3.6% identifying as multiracial). Thirty participants (4.3%) completed study activities in Spanish. The cohort was also diverse in terms of education (16.4% high school education or less, 20.8% some college, 26.5% bachelor’s degree, and 32.7% graduate degree) and annual household income. Most participants were born in the U.S. (75.1%) and at the time of recruitment, the majority were married or partnered (82.5%). Overall, NJKS participants were similar to all mothers who gave birth in NJKS from 2025-2026 in terms of race and ethnicity (**Supplemental Table 2**), but tended to be more educated (59.2% with a Bachelor’s degree or higher versus 51.9% among all NJ births) and were less likely to be born outside of the U.S. (21.4% versus 36.3% among al NJ births). Participants resided in every county across the state, with the greatest representation in Essex, Middlesex, and Hudson counties (**Supplemental Figure 2**). Of the participants who fully completed the questionnaire, 595 ordered biospecimen kits, 345 (58.0%) completed and returned them, representing 40.9% of all consented participants (**Table 1**). Among those who returned their baseline kit, the return rates for urine and the various swabs were extremely high, ranging from 98.6-99.7%. (**Supplemental Table 2**). Success rates for stool were lower (77.8%). Nearly three quarters (74.1%) of participants requested a blood collection kit of whom 85.1% successfully collected and returned the specimen.

**Table 2.** Baseline characteristics of NJKS participants overall and by recruitment source (n=691).

|  | **Social Media<br>(n=406)** | **EHR<br>(n=232)** | **CBO<br>(n=53)** | **Total<br>(N=691)** | **p-value<sup>1</sup>** |
|---|---|---|---|---|---|
| **Maternal Age (years); mean (SD)** | 33.05 (4.61) | 31.47 (5.22) | 31.52 (5.02) | 32.41 (4.91) | <0.001 |
| **Race/Ethnicity, n (%)** |  |  |  |  | <0.001 |
| Hispanic | 85 (20.9%) | 68 (29.3%) | 11 (20.8%) | 164 (23.7%) |  |
| Non-Hispanic White | 231 (56.9%) | 59 (25.4%) | 27 (50.9%) | 317 (45.9%) |  |
| Non-Hispanic Black | 26 (6.4%) | 58 (25.0%) | 8 (15.1%) | 92 (13.3%) |  |
| Asian | 32 (7.9%) | 27 (11.6%) | 3 (5.7%) | 62 (9.0%) |  |
| Multiracial | 17 (4.2%) | 7 (3.0%) | 1 (1.9%) | 25 (3.6%) |  |
| Other | 5 (1.2%) | 2 (0.9%) | 1 (1.9%) | 8 (1.2%) |  |
| Missing | 10 (2.4%) | 11 (4.7%) | 2 (3.8%) | 19 (2.7%) |  |
| **Language of participation, n (%)** |  |  |  |  | <0.001 |
| English | 401 (98.8%) | 209 (90.1%) | 51 (96.2%) | 661 (95.7%) |  |
| Spanish | 5 (1.2%) | 23 (9.9%) | 2 (3.8%) | 30 (4.3%) |  |
| **Relationship Status, n (%)** |  |  |  |  | <0.001 |
| Married/Partnered | 362 (89.2%) | 168 (72.4%) | 40 (75.5%) | 570 (82.5%) |  |
| Single/Not partnered | 31 (7.6%) | 48 (20.7%) | 9 (17.0%) | 88 (12.7%) |  |
| Other/Missing | 13 (3.2%) | 16 (6.9%) | 4 (7.6%) | 33 (4.8%) |  |
| **Household Income, n (%)** |  |  |  |  | <0.001 |
| <\$20,000 | 27 (6.7%) | 56 (24.1%) | 6 (11.3%) | 89 (12.9%) |  |
| \$20,000–\$49,999 | 42 (10.3%) | 46 (19.8%) | 9 (17.0%) | 97 (14.0%) |  |
| \$50,000–\$99,999 | 73 (18.0%) | 36 (15.5%) | 5 (9.4%) | 114 (16.5%) |  |
| \$100,000–\$199,999 | 145 (35.7%) | 38 (16.4%) | 18 (34.0%) | 201 (29.1%) |  |
| ≥\$200,000 | 83 (20.4%) | 25 (10.8%) | 7 (13.2%) | 115 (16.6%) |  |
| Missing | 36 (8.9%) | 31 (13.4%) | 8 (15.1%) | 75 (10.9%) |  |
| **Born Outside U.S., n (%)** |  |  |  |  | 0.01 |
| Yes | 74 (18.2%) | 64 (27.6%) | 10 (18.9%) | 148 (21.4%) |  |
| No | 322 (79.3%) | 156 (67.2%) | 41 (77.4%) | 519 (75.1%) |  |
| Missing | 10 (2.4%) | 12 (5.2%) | 2 (3.8%) | 24 (3.5%) |  |
| **Education Level, n (%)** |  |  |  |  | <0.001 |
| Less than high school | 6 (1.5%) | 10 (4.3%) | 3 (5.7%) | 19 (2.7%) |  |
| High school/GED | 34 (8.4%) | 52 (22.4%) | 9 (17.0%) | 95 (13.7%) |  |
| Some college/Associate’s degree | 77 (19.0%) | 56 (24.1%) | 11 (20.8%) | 144 (20.8%) |  |
| Bachelor's degree | 121 (29.8%) | 51 (22.0%) | 11 (20.8%) | 183 (26.5%) |  |
| Graduate degree | 157 (38.7%) | 52 (22.4%) | 17 (32.1%) | 226 (32.7%) |  |
| Missing | 11 (2.7%) | 11 (4.8%) | 2 (3.8%) | 24 (3.5%) |  |
| **Parity, n (%)** |  |  |  |  |  |
| Nulliparous | 169 (41.6%) | 78 (33.6%) | 24 (45.3%) | 271 (39.2%) | 0.16 |
| Parous | 216 (53.2%) | 129 (55.6%) | 23 (43.4%) | 368 (53.3%) |  |
| Missing | 21 (5.2%) | 25 (10.8%) | 6 (11.3%) | 52 (7.5%) |  |
| **History of Miscarriage, n (%)** |  |  |  |  | 0.96 |
| Yes | 83 (20.4%) | 44 (19.0%) | 9 (17.0%) | 136 (19.7%) |  |
| No | 302 (74.4%) | 163 (70.3%) | 38 (71.7%) | 503 (72.8%) |  |
| Missing | 21 (5.2%) | 25 (10.8%) | 6 (11.3%) | 52 (7.5%) |  |
| **History of Fertility Treatment, n (%)** |  |  |  |  | 0.01 |
| Yes | 66 (16.3%) | 20 (8.6%) | 8 (15.1%) | 94 (13.6%) |  |
| No | 328 (80.8%) | 197 (84.9%) | 42 (79.2%) | 567 (82.1%) |  |
| Missing | 12 (3.0%) | 15 (6.5%) | 3 (5.7%) | 30 (4.3%) |  |
| **Trimester at enrollment, n (%)** |  |  |  |  | 0.15 |
| T1 | 182 (44.8%) | 82 (35.3%) | 20 (37.7%) | 284 (41.1%) |  |
| T2 | 157 (38.7%) | 107 (46.1%) | 21 (39.6%) | 285 (41.2%) |  |
| T3 | 67 (16.5%) | 43 (18.5%) | 12 (22.6%) | 122 (17.7%) |  |

CBO=community-based organizations, EHR=electronic health records
1 Based on Welch’s one way ANOVA, Fisher’s exact test, or Kruskal-Wallis test.

### Comparison of recruitment modalities

Some differences in enrollment by recruitment modality were observed. The largest pool of screened potential participants was recruited through social media (n=1066) (**Table 1**); 60.4% of those potential participants came through Instagram, 38.2% through Facebook, and 1.4% through other social media platforms (not shown). Significantly fewer potential participants were screened through EHRs (n=738) and CBOs (n=151). Participants screened through social media were also more likely to be eligible (89.3%) than participants screened through EHRs (68.4%) and CBOs (75.5%) (p<0.001). The rate of consent among eligible women was similar among those screened through social media (52.4%), EHRs (55.8%), and CBOs (54.4%). On average, approximately 41.7, 23.5, and 5.2 new participants were recruited each month through social media, EHRs, and CBOs, respectively; cumulative monthly enrollment by recruitment modality is shown in **Figure 1**. Based on estimated recruitment mode-specific costs of $54,285, $0, and $19,547 for EHR, social media, and CBO-based recruitment respectively, we calculated the recruitment costs per consented participant to be $108.57 for social media, $0 for EHR, and $315.27 for CBOs (not shown).

**Figure 1.**
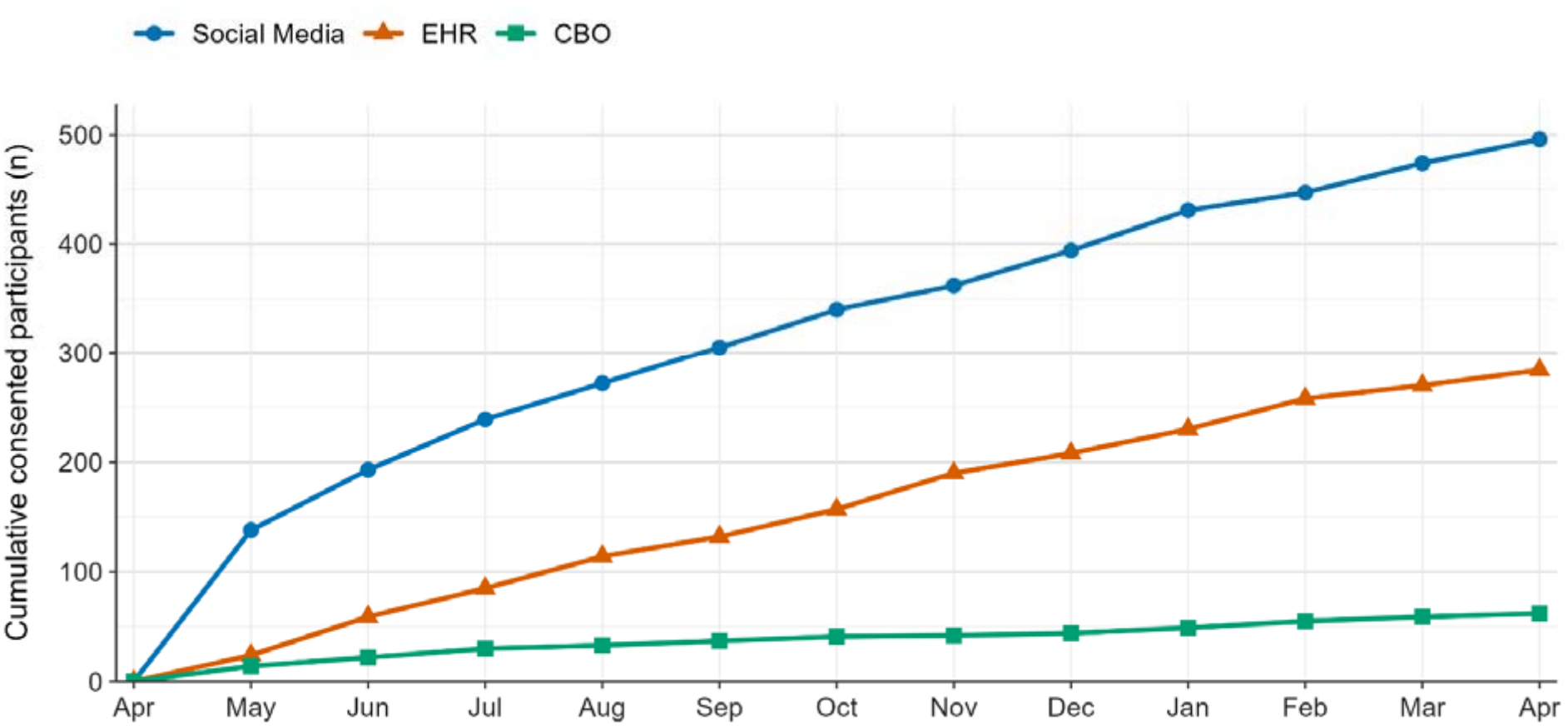
Cumulative consented NJKS study participants from May 1, 2025-April 31, 2026, by recruitment modality (n=842). CBO: community-based organizations; EHR: electronic health records

Participant characteristics differed by recruitment modality (**Table 2**). Mothers recruited through social media tended to be slightly older (mean age 33.1±4.6) and were most likely to be non-Hispanic White (56.9%) and married/partnered (89.2%). On average, they also tended to have higher household incomes and higher educational attainment compared to mothers recruited through the other modalities. By contrast, mothers recruited through EHRs had greater racial and ethnic diversity (29.3% Hispanic, 25.4% non-Hispanic White, 25.0% non-Hispanic Black, and 11.6% Asian) as well as more varied educational attainment and were more likely to participate in Spanish (9.9%). They were less often married/partnered (72.4%) and more often born outside of the U.S. (27.5%). Household incomes also tended to be lower in the EHR group. Participants recruited through CBOs were roughly similar to the social media-recruited group in race and ethnicity, but their income and educational attainment skewed somewhat lower. History of miscarriage was similar across participants from the three primary recruitment modalities, but history of fertility treatments was more common among women recruited through social media (16.3%) and CBOs (15.1%) versus EHRs (8.6%). Social media tended to have the broadest geographic reach (spanning every county), while EHR-based recruitment was focused largely on central NJ, where our health system is centered (**Supplemental Figure 3**). Despite the notable sociodemographic differences, survey completion rates did not differ significantly across the recruitment modalities (70.9-77.4%) nor were there substantial differences in biospecimen kit completion (56.2-61.5%) (**Table 1**). Completion of specified study components among consented participants overall and by recruitment modality is summarized in **Table 3**.

**Table 3.** Completion of baseline study activities among consented NJKS participants by recruitment source (n=843) ^1^.

|  | **Social Media** | **EHR** | **CBO** | **Total** |
|---|---|---|---|---|
| Total Consented, n | 499 | 282 | 62 | 843 |
| Completion of baseline study activities (questionnaire and biospecimens), n (%)<sup>2</sup> |  |  |  |  |
| Completed all baseline activities | 205 (41.1%) | 118 (41.8%) | 27 (43.5%) | 350 (41.5%) |
| Did not complete all baseline activities | 294 (58.9%) | 164 (58.2%) | 35 (56.5%) | 493 (58.5%) |
| Completed survey only | 168 (33.7%) | 82 (29.1%) | 21 (33.9%) | 271 (32.1%) |
| Completed biospecimen collection only | 0 (0.0%) | 0 (0.0%) | 0 (0.0%) | 0 (0.0%) |
| Completed neither | 126 (25.3%) | 82 (29.1%) | 14 (22.6%) | 222 (26.3%) |

CBO=community-based organizations, EHR=electronic health records
1 Completion of baseline study activities is defined as questionnaire completion and biospecimen kit collection and return.
2 Based on Fisher’s exact test with Monte Carlo simulation (100,000 replicates), there was no difference in completion of baseline activities by recruitment source (p=0.93).

There was no difference in the odds of fully completing the baseline visit in the EHR (OR: 1.32, 95%CI: 0.89, 1.95) or CBO (OR: 1.23, 95%CI: 0.66, 2.32) group compared to the social media group (**Table 4**). Few sociodemographic factors were associated with baseline visit completion. Compared to participants with a bachelor’s degree, those with less than a high school education (OR: 0.34, 95%CI: 0.11, 1.10), high school education (OR: 0.34, 95%CI: 0.18, 0.67), or some college (OR: 0.50, 95%CI: 0.29, 0.85) were less likely to have completed all baseline activities. Participants born in the US were also less likely to have completed the baseline study activities (OR: 0.43, 95%CI: 0.27, 0.69) compared to those born outside the U.S. Women who enrolled in the 2^nd^ trimester were more likely to complete their baseline activities compared to those who enrolled in the 1^st^ trimester (OR: 1.71; 95%CI: 1.19, 2.45), whereas there was no apparent difference for 3^rd^ trimester enrollees. Results of the complete case model were very similar to the primary model (**Supplemental Table 4**).

**Table 4.** Factors associated with odds of fully completing all NJKS baseline study activities based on a logistic regression model with imputation of missing covariates by MICE. (n=691).

| **Factor** | **OR (95% CI)** | **p-value** |
|---|---|---|
| **Recruitment method** |  |  |
| Social media | REF | REF |
| EHR | 1.32 (0.89, 1.95) | 0.17 |
| CBO | 1.23 (0.66, 2.32) | 0.52 |
| **Maternal age** | 1.04 (0.99, 1.08) | 0.09 |
| **Maternal race/ethnicity** |  |  |
| Non-Hispanic White | REF | REF |
| Non-Hispanic Black | 0.72 (0.40, 1.32) | 0.29 |
| Hispanic | 0.82 (0.51, 1.31) | 0.40 |
| Asian | 1.00 (0.49, 2.02) | 0.99 |
| Multiracial | 0.81 (0.33, 1.97) | 0.63 |
| Other | 0.52 (0.11, 2.39) | 0.40 |
| **Maternal education** |  |  |
| Less than high school | 0.34 (0.11, 1.10) | 0.07 |
| High school | 0.34 (0.18, 0.67) | 0.002 |
| Some college | 0.50 (0.29, 0.85) | 0.01 |
| Bachelor’s degree | REF | REF |
| Graduate degree | 1.14 (0.74, 1.76) | 0.54 |
| **Annual Household income (\$)** |  |  |
| <\$20,000 | 1.37 (0.62, 3.02) | 0.43 |
| \$20,000-\$49,999 | 0.94 (0.48, 1.86) | 0.86 |
| \$50,000-\$99,999 | 0.83 (0.49, 1.41) | 0.49 |
| \$100,000-\$199,999 | REF | REF |
| ≥\$200,000 | 1.08 (0.65, 1.78) | 0.77 |
| **Partner status** |  |  |
| Married/partnered | REF | REF |
| Single/not partnered | 0.77 (0.44, 1.34) | 0.36 |
| **Born outside of U.S.** |  |  |
| Yes | REF | REF |
| No | 0.43 (0.27, 0.69) | <0.001 |
| **Employed** |  |  |
| Yes | 1.03 (0.67, 1.58) | 0.91 |
| No | REF | REF |
| **Parity** |  |  |
| Nulliparous | 0.74 (0.50, 1.09) | 0.13 |
| Parous | REF | REF |
| **History of miscarriage** |  |  |
| Yes | 0.74 (0.48, 1.15) | 0.18 |
| No | REF | REF |
| **History of fertility treatment** |  |  |
| Yes | 0.77 (0.46, 1.27) | 0.30 |
| No | REF | REF |
| **Trimester at enrollment** |  |  |
| T1 | REF | REF |
| T2 | 1.71 (1.19, 2.45) | 0.004 |
| T3 | 1.02 (0.64, 1.63) | 0.94 |

CBO=community-based organizations, EHR=electronic health records

## Discussion

Overall, our results demonstrate that fully remote recruitment and engagement is feasible for a pregnancy cohort study with intensive biospecimen collection, particularly when confined to a relatively small geographic area such as the state of NJ. We successfully recruited ∼70 participants/month who represented all 21 counties across the state, reflecting more rapid enrollment and a broader catchment area than could ordinarily be achieved through a traditional pregnancy cohort study reliant on recruitment at a single (or small number of) clinical site(s). The resulting sample approximated the racial/ethnic makeup of all NJ births. Social media was the most efficient source of recruitment of eligible participants, followed by EHRs and then CBOs. The average participants recruited through the three modalities differed considerably, with participants recruited via social media generally having the highest socioeconomic status and those recruited through EHRs having the lowest. Social media-based recruitment also resulted in the broadest geographic reach, while EHR recruitment engaged participants from a smaller number of central NJ counties where our health system predominates. Despite the demographic differences, completion of study activities was nearly identical across the three recruitment modalities, suggesting that once in the study, protocols for remote data and sample collection were effective for a diverse array of participants.

Although online data collection has been used in research in limited ways in research for many years, it rapidly expanded during the COVID-19 pandemic, when many clinical research studies were forced to curtail in-person activities and by necessity, pivoted to alternative, largely online, forms of recruitment and data collection (11). That transition offered unexpected benefits in terms of accessing participants who ordinarily cannot (or will not) travel to in-person study visits and reducing participant burden. These issues are particularly salient for birth cohorts like NJKS as pregnant women and new mothers (who often also have other young children in the house) frequently see time commitment and travel as major barriers to participation in research studies (3). Our sample was both geographically diverse and sociodemographically similar to the larger NJ population suggests that remote pregnancy cohort studies can successfully attract a broad array of participants, perhaps even more so than through traditional clinic-based recruitment. Anecdotally, our team’s observations support this assertion; concurrent to the NJKS, our team was conducting in person recruitment at two central NJ hospitals as a site for the NIH’s Environmental Influences on Child Health Outcomes (ECHO) study (12). While the recruited ECHO pregnancies represented the demographics of the local area served by those hospitals, not surprisingly they were less similar to the overall demographics of NJ (unpublished).

Social media is increasingly seen as a useful means of recruitment into research studies. A recent review identified nearly 100 studies that used social media recruitment between 2011-2022 (13). Of those, only a small fraction focused on pregnant women, such as the Dutch PRIDE study which found that women recruited through Facebook tended to be more diverse than participants recruited through obstetric providers but also tended to have more missing data and greater risk of loss to follow-up (14). Other studies attempting to recruit pregnant women through social media have struggled, suggesting that that approach is not foolproof for reaching this group (15). Among the more successful studies to use social media to engage reproductive-age women in research has been the U.S. and Canada-based PRESTO preconception cohort, which found that Facebook was the most reliable and efficient recruitment method (as of their initial 2015 publication), although notably, recruitment for that study skewed toward an educated, non-Hispanic White demographic, as we also observed in our social media-based sample (8). In a sister Danish preconception study, over 80% of their 8258 participants were recruited online (e.g., via Facebook and medical websites) and costs per participant were ∼30% lower than in-person recruitment, suggesting additional financial and efficiency benefits (16). In our experience, the assistance of a company specializing in social media recruitment, although costly, was essential, as building a social media presence for a new study from scratch is challenging and outside of the purview of most researchers. It was effective in identifying eligible participants and facilitated rapid enrollment. At roughly $108 per consented participant, however, the cost of recruitment through social media far exceeded that of the other recruitment modalities, which is another important consideration for future studies considering that approach. However, a more complete economic comparison across recruitment sources would require more detailed accounting of staff effort and other resources, which we did not perform.

Several other studies have attempted to enroll participants through EHR portal messaging as we did here. For example, Navar et al. (2025) examined the success of research recruitment messages sent to 84,062 individuals across 23 studies in the University of Texas Southwestern medical system, finding that ∼35% actually viewed the messages, but only 7.4% expressed interest in participation. There were differences in view rates, interest, and enrollment by sociodemographic factors, moreover, with males and Black patients less likely to enroll (17). Similarly, in a study of cancer patients evaluating interest in completing a survey, non-White and older patients were less likely to view the message or express interest (18). While we did not formally evaluate the EHR messaging “pipeline” here, we note that EHR-based recruitment yielded a sample that was quite diverse in terms of race and ethnicity, income, and educational attainment, much more so than the other recruitment modalities. It was also the major source of Spanish-speaking participants. EHR-based recruitment offered several other advantages, including that pushing out study invitations through the patient portal could be done easily on a weekly basis at no cost in our health system. Beyond that, recruitment through EHRs lessened challenges associated with accessing medical records for data abstraction as all participant records within our hospital system were readily available to the trained study staff and we were able to easily confirm participants’ pregnancies in the EHR. This contrasts with participants recruited through social media and CBOs, many of whom were receiving care through other NJ hospital systems, making accessing their medical records and pregnancy confirmation considerably more logistically challenging and time-consuming.

Several prior studies compared recruitment for remote research through CBOs to other methods. We previously evaluated uptake of at-home COVID-19 testing in Black and Latino communities in NJ, comparing outreach through CBOs and health care organizations (19). In that study, recruitment through CBOs far exceeded that of health care organizations (91% vs 9% of enrollees), with COVID-19 test kit orders and test completion significantly greater in the CBO-recruited group. In contrast, in the current study, recruitment through CBOs was much slower than through the other sources, which may reflect the different target populations, the study topic, and the perceived urgency of the public health issue. We observed slightly (non-significantly) higher completion of study activities among those recruited through CBOs versus other sources here, which is somewhat consistent with results from the Florida Health and Ancestry Study pilot study. In that study, CBO-recruited participants were more likely to return saliva kits by mail (73-90%) than the respondents recruited through a paid panel provider (32-69%) (20). A systematic review of recruitment strategies to engage vulnerable populations further suggested that community-based recruitment approaches were often less successful than other approaches but benefited from generating trust in the research, which could promote retention (21).

The pace of recruitment (∼70 participants/month across the three recruitment sources), far exceeded what could ordinarily be achieved in a single-site pregnancy cohort. This rapid recruitment was possible even with limited study staff (2 full-time study coordinators as well as part-time lab and data managers) given that much of the study management was automated through REDCap including questionnaire administration and reminders. Downsides to this remote enrollment included the greater attrition at each step than would be expected in a clinic-based study. For example, in this study, only 74% and 42% of women who consented to participate actually completed their baseline questionnaires and biospecimen collection, respectively. By comparison, in traditional, clinic-based studies, questionnaire and sample collection frequently occur immediately following consent resulting in nearly 100% completion, with little opportunity for loss. While there were no differences in completion by recruitment source, women with lower educational attainment were less likely to complete all study activities as were women who had been born in the U.S. Findings of differential loss of less educated participants is consistent with other longitudinal cohorts in which more marginalized participants are more likely to be lost to follow-up over time (22, 23). More generally, concerns around long-term retention may be heightened among remote cohorts in which there is relatively little opportunity for developing relationships with trusted study staff, a key factor in retention in some studies (24, 25). The potential for differential loss to follow up which may pose threats to internal validity is a concern and moving forward, may require the use of statistical methods to correct for such attrition. For that reason, activities to enhance retention may be particularly beneficial in the remote context and include personalized feedback (such as return of individual results), frequent text notifications and reminders, and participant newsletters and webinars, though empirical evidence of their effectiveness in supporting retention remains limited (26). Direct participant engagement through video-based virtual encounters (using conferencing apps like Zoom) is another potential route to enhance retention, though it increases staffing demands and costs.

While online recruitment is well-suited to survey research, the addition of biospecimens presents challenges related to the self-collection of samples as well as their timely shipment to the research team. Here, self-collection of biospecimens in the remote setting proved to be highly feasible with most participants returning kits including all of the required biospecimen types in good condition. Collection of swabs (skin, oral, nasal, vaginal) and urine were particularly successful (>98%), with stool less successful (78%), as anticipated. Given the novelty of at-home self-collection of blood samples using microneedle devices and the lack of published data demonstrating their acceptability among the general public, in our study, that collection was presented to participants as optional (and separately incentivized). Nonetheless, nearly half of the participants who were shipped a biospecimen kit requested a blood collection device (44%) and ultimately, 85% of those who received a collection device returned a blood sample, demonstrating the high feasibility. This success was supported by anecdotal participant feedback that the blood draw was easy and painless. A spin-off pilot study in PRESTO similarly evaluated mail-based biospecimen collection (urine samples and finger prick), with 69% of participants agreeing to complete the at-home collection and shipment protocol compared to 39% who agreed to in-person biospecimen collection visits (27). In the PRESTO pilot, minor deviations in protocols were common including samples arriving thawed and mail carriers not adhering to scheduled pick-ups. In our study, this was less of an issue given the use of couriers and Uber Health to cover the smaller geographic area, nonetheless managing the return of biospecimen kits was staff-intensive and there were occasional minor deviations such as courier delivery to the wrong laboratory address. We also experienced a small number of participant collection errors such as using a collection tube for the wrong type of sample, however these were uncommon and as needed, video tutorials and written instructions were updated to prevent future errors. Nevertheless, errors in sample collection may have been more frequent than had a trained staff member overseen collection as in clinic-based studies. Overall, these initial findings support our ability to establish a robust biorepository of pregnancy biospecimens through remote engagement. In the next phase of the study, mothers will collect biospecimens from their babies (including optional blood samples) which will provide further insight into opportunities and challenges of at-home biospecimen self-collection. Data from our preparatory focus groups indicated that mothers felt they would be less willing to provide biospecimens from their babies (4), however such hesitation may have lessened after the mothers had successfully participated in their own specimen collection during the prenatal phase.

One of the unique challenges of remote studies is validating eligibility to participate, particularly when there are financial incentives for participation that may encourage scams. Best practices including enabling IP address tracking, checking duplicate responses, and other attention and manipulation checks (11). For our study, we developed several additional mechanisms to ensure that participants were actually pregnant and residing in state. First, as part of the consent process, participants were required to agree to allow the team to access their medical records related to the current pregnancy and additionally, all prenatal urine specimens provided underwent hCG testing (with all pregnancies successfully confirmed). No incentive was provided until the biospecimen kit was received and the pregnancy confirmed. Second, addresses were confirmed at enrollment, and biospecimen kits were only sent to (and picked up from) NJ addresses to reduce the potential for people living out of state to attempt to participate. It is plausible that some people who did not complete the screener or who consented but then did not return the biospecimen kits were not truly eligible to participate and were dissuaded from further engagement at that point. Despite these precautions, it remains possible that highly motivated, non-eligible individuals could attempt to participate and remote studies must plan validation checks carefully.

We note several strengths of this research. To our knowledge, this is one of the first large-scale studies to directly compare multiple recruitment approaches for a remote pregnancy cohort which is useful given the rise in decentralized or remote data collection for clinical and epidemiologic research. Our results demonstrate the feasibility of building a racially and ethnically representative cohort with broad geographic reach using fully remote methods. Second, our study design allowed us to closely track points in the process at which potential participants were lost and to compare recruitment and engagement success rates throughout the recruitment pipeline. We evaluated not only survey completion but biospecimen collection, which is a critical element of most biomedical studies, but understudied in remote settings. We were able to determine the success rate for a range of biospecimen sample types (e.g., blood, stool, urine, swab) which can inform the design of future remote collection studies in both pregnant and non-pregnant adults.

Limitations of the study include that participation required basic digital literacy to complete study activities online and internet access. Given the target population (reproductive-age women) and the current near ubiquity of internet access, we do not expect that was a major barrier to participation. We worked with several CBOs that have considerable reach throughout NJ, but we could not quantify how many women received study information through those organizations. Due to the ongoing nature of this work, the current analysis focuses only on engagement through the first full visit; thus, we cannot yet report on retention over the longer follow-up period which will extend until participating children are at least age two years. Finally, we cannot formally evaluate the relative recruitment costs through these multiple modalities compared to traditional in-person recruitment, however we expect that the costs were considerably less due to the reduced staffing required for the remote format.

In conclusion, our results demonstrate the feasibility of rapidly conducting a fully remote, state-wide pregnancy cohort that includes extensive self-collection of biospecimens. We found that recruitment through social media yielded the most participants and the greatest geographic reach, however EHR-based recruitment was also strong and offered lower costs, a more diverse sample, and direct access to medical records. While attrition from consent to full completion of the first visit was greater than expected in clinic-based studies, that loss did not differ by recruitment source. Moving forward, we will continue to evaluate participant engagement through this novel format, using strategies to optimize retention.

## Data Availability

All data produced in the present study are available upon reasonable request to the authors

## Acknowledgments

This work was primarily supported by the State of New Jersey with additional support through NIH awards U01AI22285, UM1TR004789, T32ES007148, and P30ES005022 as well as the Emch, Zlinkoff, and C&D Foundations. We thank the NJKS participants and staff, including Tracy Andrews. We additionally thank the faculty and staff who participated in preparatory working groups. We would like to acknowledge the support of the staff at the Partnership for Maternal and Child Health of Northern New Jersey, Central Jersey Family Health Consortium, and The Cooperative.

## Contributor Roles

EB and MB conceptualized the study, led the investigation, oversaw project administration, and supervised data collection. ESB led writing of the original draft, while MB acquired funding and reviewed and edited the manuscript. MW was involved in conceptualization and investigation and contributed to manuscript writing. HC, AL, NM, and PG led data acquisition and curation as well as contributing to formal analysis, visualization, and writing. SA and DD supported data curation and formal analysis and reviewed and edited the manuscript. HPM, CV-R, VP, AJ, and AEG contributed to project administration and data curation. HPM, CV-R, and AJ contributed to writing the original draft while AEG, VP, and MJ reviewed and edited the manuscript. MJ additionally led project administration and provided supervision. MT-W, ZG, and LV contributed to methodology and validation as well as reviewing and editing the manuscript. RAP, GB, DBH, and MGD-B contributed to conceptualization, investigation, and reviewed and edited the manuscript.

## Data availability

Because data collection is still ongoing in the NJKS, interested investigators should contact the corresponding author about data availability.

