## Supplemental Materials for "Formation of a U.S. state-wide observational pregnancy cohort using remote methodologies"

**Supplemental Material.**

**Supplemental Table 1. Reasons for ineligibility of potential participants who screened as ineligible for the NJKS (n=300).**

| **Reason** | **N (%)** |
| --- | --- |
| Not pregnant | 151 (50.3) |
| Not willing to grant access to medical records | 100 (33.3) |
| Gestational age ≥36 weeks at screening | 31 (10.3) |
| Not a resident of New Jersey | 21 (7.0) |
| Not planning to keep the child | 11 (3.7) |
| Under 18 years of age | <5 |

Note: Participants may have more than one reason for ineligibility therefore percentages sum to >100%.

**Supplemental Table 2. Demographic factors among NJKS participants and all NJ births (2025-2026).**

|  | **NJKS participants (N=691)** | **All NJ births 2025-2026^1^** |
| --- | --- | --- |
| **Maternal Age (years); median** | 32.89 | 32 |
| **Race/Ethnicity, n (%)** | <0.001 |  |
| Hispanic | 164 (23.7%) | 50,986 (29.9%) |
| Non-Hispanic White | 317 (45.9%) | 80,329 (47.2%) |
| Non-Hispanic Black | 92 (13.3%) | 18,429 (10.8%) |
| Asian | 62 (9.0%) | 18,122 (10.6%) |
| Multiracial | 25 (3.6%) | 2,250 (1.3%) |
| Other | 8 (1.2%) | 179 (0.1%) |
| Missing | 19 (2.7%) | NA |
| **Relationship Status, n (%)** | <0.001 |  |
| Married/Partnered | 570 (82.5%) | 119,549 (70.0%)^2^ |
| Single/Not partnered | 88 (12.7%) | 52,076 (30.0%) |
| Other/Missing | 33 (4.8%) | NA |
| **Born Outside U.S., n (%)** | 0.01 |  |
| Yes | 148 (21.4%) | 59,985 (36.3%) |
| No | 519 (75.1%) | 105,101 (63.7%) |
| Missing | 24 (3.5%) | NA |
| **Education Level, n (%)** | <0.001 |  |
| Less than high school | 19 (2.7%) | 13,459 (7.9%) |
| High school/GED | 95 (13.7%) | 38,171 (22.4%) |
| Some college/Associates degree | 144 (20.8%) | 30,365 (17.8%) |
| Bachelor's degree | 183 (26.5%) | 88,565 (51.9%) |
| Graduate degree | 226 (32.7%) |  |
| Missing | 24 (3.5%) | NA |
| **Parity, n (%)** |  |  |
| Nulliparous | 271 (39.2%) | 70371 (41.2%) |
| Parous | 368 (53.3%) | 100,227 (59.8%) |
| Missing | 52 (7.5%) | NA |

1 Data obtained from NJ DOH website (NJ SHAD) and are based on 2025-2026 birth record data reported as of 11/5/26. Data are updated monthly and denominators vary based on the variables of interest (~165,000-172,000 births). As such, these should be considered rough estimates of NJ births.

2 NJ Birth record data only distinguishes married versus not married, whereas NJKS groups married/partnered vs non-married/not partnered.

**Supplemental Table 3. Completion of maternal biospecimen collections by specimen type among NJKS participants who returned their biospecimen kit (n=352).**

| **Maternal specimen** | **N (%) returned** |
| --- | --- |
| Urine | 349 (99.1) |
| Forehead skin swab | 349 (99.1) |
| Nasal swab | 351 (99.7) |
| Oral (buccal) swab | 350 (99.4) |
| Forearm swab | 351 (99.7) |
| Vaginal swab | 347 (98.6) |
| Stool sample | 274 (77.8) |
| Blood (optional)* | 225 (67.6) |

* Only 261 participants requested a blood kit so 85.1% of those requesting a kit returned a sample; numbers do not include 19 participants who could not order a kit during a supplier shortage.

**Supplemental Table 4.** **Logistic regression model examining factors associated with odds of fully completing all NJKS baseline study activities based on complete cases. (n=566).**

| **Factor** | **OR (95% CI)** | **p-value** |
| --- | --- | --- |
| **Recruitment method**  Social media  CBO  EHR | REF  1.24 (0.60, 2.55)  1.32 (0.86, 2.04) | REF  0.56  0.21 |
| **Maternal age** | 1.04 (1.00, 1.09) | 0.06 |
| **Maternal race/ethnicity**  Non-Hispanic White  Non-Hispanic Black  Hispanic  Asian  Multiracial  Other | REF  0.93 (0.48, 1.80)  0.83 (0.50, 1.38)  1.10 (0.50, 2.40)  0.73 (0.27, 1.94)  0.69 (0.12, 3.96) | REF  0.82  0.48  0.82  0.52  0.68 |
| **Maternal education**  Less than high school  High school  Some college  Bachelor’s degree  Graduate degree | 0.27 (0.06, 1.12)  0.34 (0.16, 0.72)  0.47 (0.26, 0.83)  REF  1.05 (0.66, 1.68) | 0.07  0.005  0.01  REF  0.83 |
| **Annual Household income ($)**  <$20,000  $20,000-$49,999  $50,000-$99,999  $100,000-$199,999  ≥$200,000 | 1.33 (0.56, 3.16)  0.95 (0.47, 1.94)  0.84 (0.49, 1.44)  REF  1.09 (0.65, 1.84) | 0.51  0.89  0.53  REF  0.74 |
| **Partner status**  Married/partnered  Single/not partnered | REF  0.89 (0.47, 1.70) | REF  0.73 |
| **Born outside of U.S.**  Yes  No | REF  0.39 (0.24, 0.66) | REF  <0.001 |
| **Employed**  Yes  No | 0.91 (0.56, 1.48)  REF | 0.71  REF |
| **Parity**  Nulliparous  Parous | 0.74 (0.49, 1.13)  REF | 0.17  REF |
| **History of miscarriage**  Yes  No | 0.72 (0.46, 1.14)  REF | 0.16  REF |
| **History of fertility treatment**  Yes  No | 0.81 (0.47, 1.40)  REF | 0.45  REF |
| **Trimester at enrollment**  T1  T2  T3 | REF  1.69 (1.13, 2.53)  0.90 (0.53, 1.53) | REF  0.01  0.70 |

CBO=community-based organizations, EHR=electronic health records

**Supplemental Figure 1. NJKS study flow with participant counts.**

**Participant flow through study activities**

Participants screened

(n=2278)

Other/Unknown recruitment modality (N=323)

**Screening**

Known recruitment modality (N=1955)

CBO (n =151)	Social Media (n=1066)	EHR (n=738)

Ineligible (n=300)

Incomplete screener (n=84)

Eligible participants (N=1571)

CBO (n =114)	Social Media (n=952)	EHR (n=505)

**Eligibility**

No consent (n=728)

Consented participants (N=843)

CBO (n =62)	Social Media (n=499)	EHR (n=282)

**Consent**

Baseline questionnaire not completed (n=222)

Completed baseline questionnaire (N=621)

CBO (n =48)	Social Media (n=373)	EHR (n=200)

Biospecimen kit not returned (n=271)

**Study Activities**

Biospecimen kit returned (N=350)

CBO (n =27)	Social Media (n=205)	EMHR (n=118)

**Supplemental Figure 2. Geographic distribution of consented NJKS participants (n=843)^1^. Panel A shows the number of participants per NJ county. Panel B shows the number of participants per 100,000 county residents.**

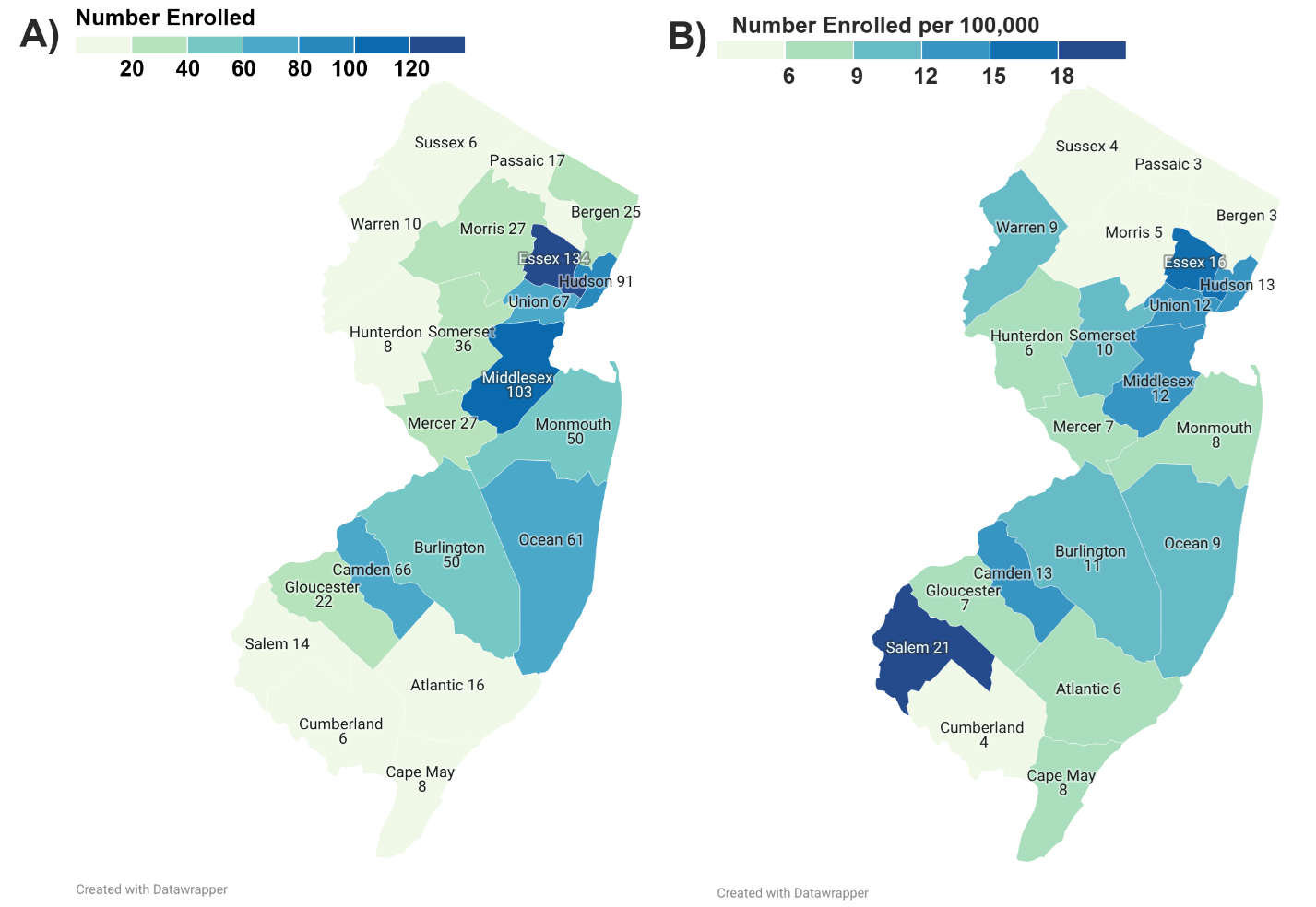

1 Two consented participants did not provide data on county of residence.

**Supplemental Figure 3. Geographic distribution of consented NJKS participants (n=843)^1^ by recruitment modality. Panels A-C show the raw number of participants per NJ county. Panels D-F show the number of participants per 100,000 county residents.**

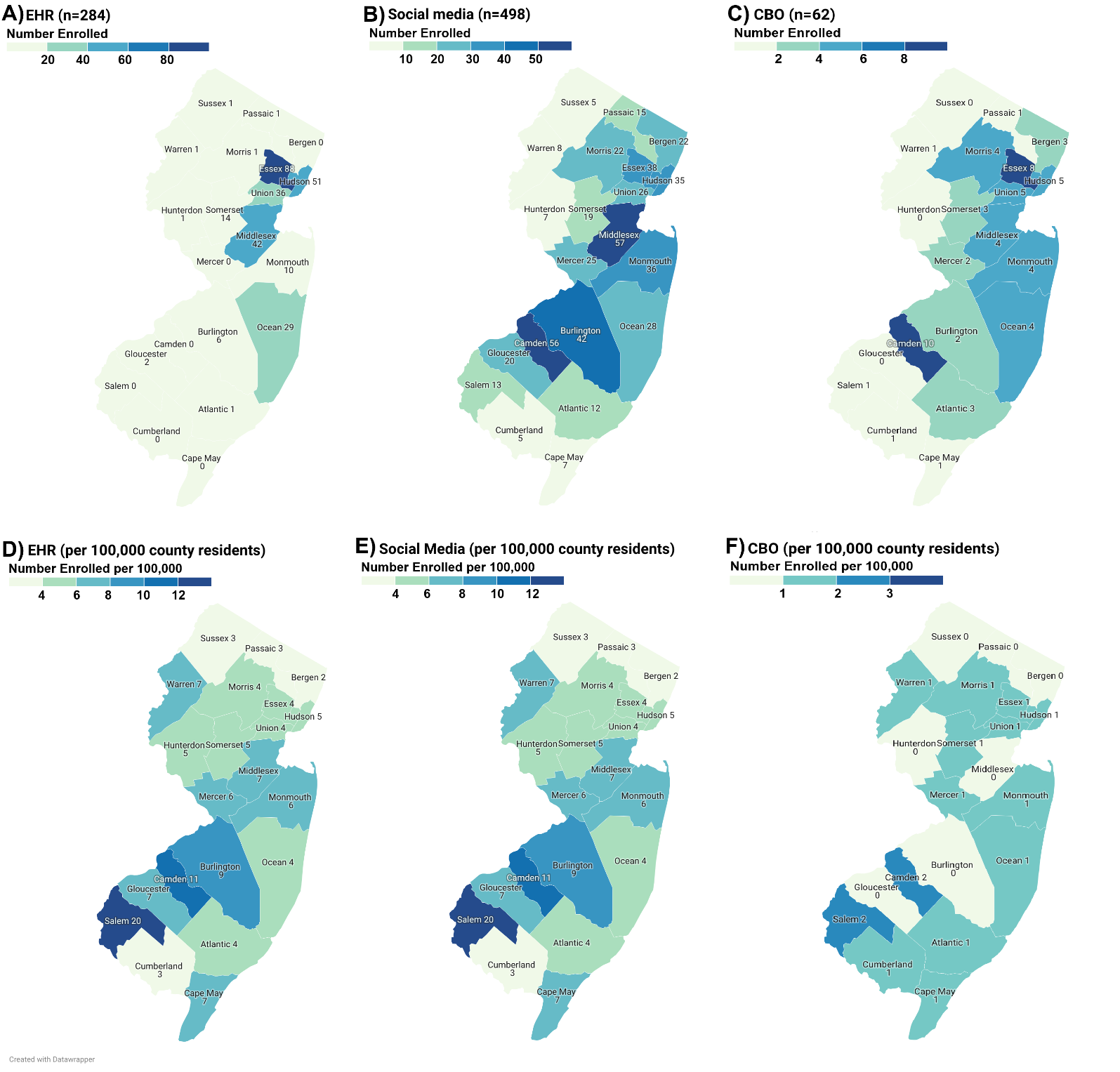

CBO: community-based organization; EHR: electronic health records

1 Two consented participants did not provide data on county of residence.
